# Beyond administrative boundaries: Peri-urban expansion, ambient PM2.5 exposure and estimated attributable mortality in Chitungwiza, Zimbabwe

**DOI:** 10.64898/2026.12.15.26370403

**Authors:** Handsome Bongani Nyoni, Daniel Tigere, Arthur Shirichena, Lesly Chawira, Perez Livias Moyo

## Abstract

Urban air pollution assessments based on administrative boundaries may exclude growing peri-urban populations in African cities. We integrated satellite, population, building and road data for Chitungwiza, Zimbabwe, and surrounding areas to characterise urban expansion, ambient fine particulate matter (PM_2.5_) exposure and modelled mortality burden relative to the 2021 World Health Organization (WHO) guidelines. Built-up surface in the 3 km peri-urban band increased from 1.5 to 9.5 km² between 1990 and 2025, compared with 8.7 to 11.7 km² inside the district. The band contained 26.4% of the combined population in 2025 and accounted for approximately 67% of additional buildings between 2016 and 2023. In 2025, 53% of mapped road length in the band was classified as tracks, compared with 6% inside. Population-weighted annual PM_2.5_ inside Chitungwiza ranged from 12.2 to 19.8 µg/m³ (2000–2022), and estimated daily concentrations exceeded 15 µg/m³ on an average of 262 days annually (2017–2022). A screening-level mortality model estimated 192 attributable deaths annually in 2018–2022 (relative-risk sensitivity range: 147–214), using national crude mortality as a proxy. In a separate mapped domain, 25.5% of estimated mortality occurred outside the district. These findings illustrate the sensitivity of urban health burden assessment to geographical coverage and identify infrastructure disparities requiring targeted monitoring. Road-specific exposure and local mortality were not directly measured. Cross-boundary surveillance and validated local exposure and mortality data are needed to support equitable environmental health planning.

## Introduction

Ambient fine particulate matter (PM_2.5_) is the leading environmental risk factor for death worldwide (Brauer et al., 2024; Fuller et al., 2022), and the burden is rising in African cities, where populations are growing fastest (Güneralp et al., 2017)and monitoring is sparse (Fisher et al., 2021; Katoto et al., 2019). Most African countries have few or no regulatory monitors(Amegah & Agyei-Mensah, 2017; Katoto et al., 2019; Southerland et al., 2022), but satellite-derived products now give daily and annual PM_2.5_ at about 1 km everywhere (Van Donkelaar et al., 2021; Wei et al., 2023), which makes city-level exposure assessment possible without ground networks.

The health case for acting on PM_2.5_ is strong at every timescale. Long-term exposure raises natural-cause mortality by about 8% for each 10 µg/m³, with larger effects on cardiovascular and respiratory deaths and lung cancer (Burnett et al., 2018; Chen & Hoek, 2020). Short-term peaks matter too: in 652 cities, each 10 µg/m³ rise in daily PM_2.5_ raised daily mortality by 0.68% (Liu et al., 2019), and a WHO-commissioned review confirmed short-term effects of both PM_2.5_ and coarser PM_10_ on mortality(Orellano et al., 2020). Children and pregnancies are especially affected: PM_2.5_ raises the risk of acute lower respiratory infection in young children (Mehta et al., 2013), and across sub-Saharan Africa it has been linked to infant mortality (Heft-Neal et al., 2018)and to preterm birth and low birth weight (Bachwenkizi et al., 2022). People in informal settlements carry higher baseline risks from crowding, poor sanitation and limited access to care (Ezeh et al., 2017; Lilford et al., 2017), so the same exposure can do more harm there than in a serviced suburb.

Urban growth in Zimbabwe has not followed the planned city. Since 2000, economic decline, land reform on the urban fringe and weak enforcement have moved much new housing to peri-urban land, often sold by informal land developers, known locally as land barons, outside the approved layouts (Bhanye et al., 2024; Muchadenyika & Williams, 2016; Rwodzi & Muzorewa, 2023). These settlements are built ahead of water, sanitation and roads, and residents depend on earth tracks (Chirisa & Muhomba, 2013; Chitekwe-Biti et al., 2012; Matamanda, 2020).

The Regional, Town and Country Planning Act [Chapter 29:12], Environmental Management Act [Chapter 20:27] and section 73 of the Constitution of Zimbabwe provide a policy context for environmental protection and health-oriented planning. Infrastructure provision may lag residential expansion, creating potential environmental health disadvantages. Vehicle movement on unpaved roads can resuspend fine and coarse particles, particularly under dry conditions (Amato et al., 2009; Etyemezian, 2003; Samiksha et al., 2017). Soil and road dust contributed to dry-season PM_2.5_ in Nairobi (Gaita et al., 2014). However, regional satellite-derived PM_2.5_ cannot independently identify road-specific emissions or near-road exposure, making infrastructure indicators complementary rather than equivalent to pollution measurements.

Chitungwiza, approximately 25 km south-east of central Harare, provides a case study of residential expansion across municipal boundaries into neighbouring Seke and Harare Rural districts. Studies document informal land allocation and planning challenges in peri-urban Zimbabwe (Bhanye et al., 2024; Rwodzi & Muzorewa, 2023), while earlier remote sensing research examined urban growth without explicitly assessing exposure (Kamusoko & Gamba, 2015). The legal planning status of individual developments cannot be inferred from satellite imagery or their location outside the district.

Although satellite-derived pollution products support exposure assessment in monitoring-scarce settings, administrative definitions of cities may omit populations in expanding settlements. The resulting spatial mismatch can affect the coverage of exposure and health burden estimates, even where ambient concentrations vary little across space. Quantifying this mismatch is relevant to environmental health surveillance and resource allocation in rapidly urbanising settings. Road infrastructure disparities provide a complementary indicator of potential environmental disadvantage, but do not establish differences in individual exposure or health outcomes.

We aimed to assess how peri-urban expansion and population redistribution relate to the geographical coverage of ambient air pollution and modelled health burden assessments. Specifically, we quantified (i) residential development, population and mapped road infrastructure inside and outside Chitungwiza; (ii) annual and daily ambient PM_2.5_ relative to WHO guidelines; (iii) estimated attributable mortality and the proportion occurring beyond the district within the mapped domain; and (iv) the implications of infrastructure disparities and illustrative air quality improvement scenarios for public health planning. The study is a descriptive spatial assessment and screening-level health impact assessment, not a causal evaluation of road dust or urban growth.

## Methods

### Study area

Chitungwiza district covers 49.0 km² and is divided into 25 wards (Fig. 1). We defined the edge as the 132 km² band within 3 km outside the district boundary, which takes in the fastest-growing parts of Seke and Harare Rural districts. Ward boundaries are the ZIMSTAT and OCHA 2020 set distributed by geoBoundaries (Runfola et al., 2020), at a pinned release. All maps and areas use UTM zone 36S on a common grid. For the ward panel, we used all 25 Chitungwiza wards and every ward within 12 km of the district (53 wards in total). The 3 km band is the primary domain for development and infrastructure comparisons; the wider 53-ward panel is used for ward-level exposure summaries, and the rectangular 20 × 14 km map domain is used for gridded mortality burden. These domains are reported separately and are not treated as equivalent functional urban boundaries. Table 1 lists every dataset, its resolution and period, and S1 Table gives the full ward panel.

**Fig 1.**
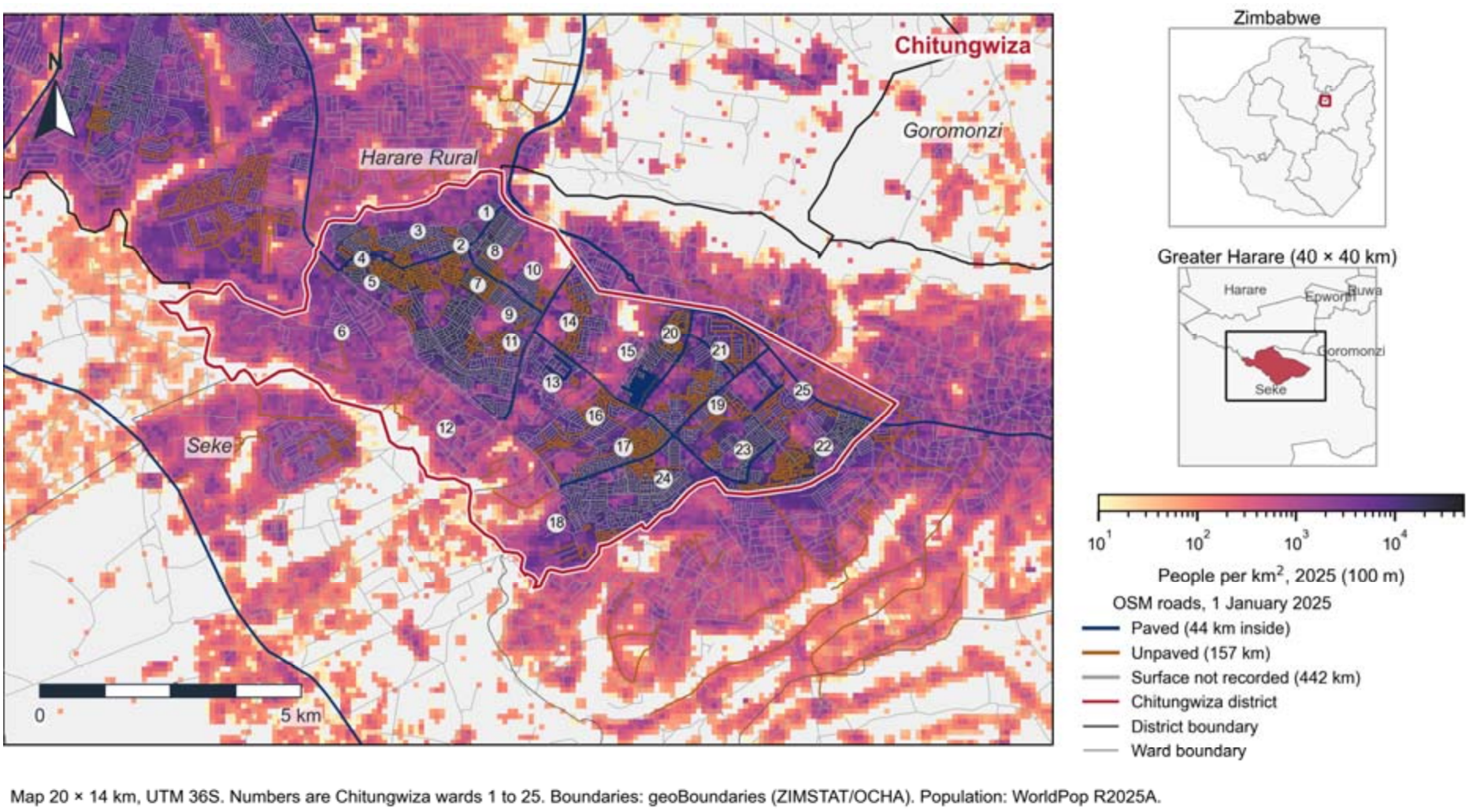
Chitungwiza district, its wards and road network in 2025. Population per km² in 2025 (WorldPop R2025A, 100 m cells, log scale) under OpenStreetMap roads on 1 January 2025, coloured by surface (paved, unpaved, not recorded). Numbers mark the 25 Chitungwiza wards; neighbouring districts are labelled in italics. Insets locate the map in Zimbabwe and in Greater Harare. Map 20 × 14 km, UTM 36S; boundaries from geoBoundaries (ZIMSTAT and OCHA).

**Table 1.** Open data used in the study.

| **Theme** | **Dataset** | **Resolution** | **Period** | **Use** |
|---|---|---|---|---|
| Built-up area | GHSL GHS-BUILT-S R2023A | 100 m | 1990 to 2025, 5-yearly | Built-up surface share |
| Buildings | Google Open Buildings Temporal v1 | 4 m (to 100 m) | 2016 to 2023, annual | Building counts, year built |
| Built and bare surface | Landsat 5 TM, 8 and 9 OLI (Collection 2) | 30 m | 1990 to 2025 | Dry-season NDBI (Eq 1) |
| Population | WorldPop GP and R2025A | 100 m | 2000 to 2020; 2015 to 2025 | Exposure, weights, deaths |
| Roads | OpenStreetMap history (OSM, Overpass) | Vector | 2008 to 2025 | Length by class and surface |
| Annual PM<sub>2.5</sub> | V5.GL.04 (ACAG) | 0.01° | 2000 to 2022 | Annual exposure (Eq 2), deaths |
| Daily PM<sub>2.5</sub> | GHAP D1K | 1 km | 2017 to 2022 | Days above 15 µg/m³ |
| Boundaries | geoBoundaries gbOpen ZWE ADM2 and ADM3 | Vector | 2020 | District, wards |
| Mortality | World Bank crude death rate | National | 2000 to 2022 | Baseline deaths (Eq 4) |

All datasets are open; access details are in the Data availability statement.

### Urban growth: built-up area, buildings and NDBI

Built-up area came from the Global Human Settlement Layer built-up surface (GHS-BUILT-S, release 2023A), which gives the built-up share of each 100 m cell in five-year epochs from 1990 to 2025 (Pesaresi et al., 2024). Buildings came from Google Open Buildings Temporal, which estimates building presence and counts each year from 2016 to 2023 from Sentinel-2 imagery at an effective resolution of 4 m (Sirko et al., 2023). Its counts are stored on a 0.5 m grid, so we sampled them at 4 m, multiplied by 64 to restore counts, and averaged to 100 m. We mapped the first year in which each 100 m cell had gained at least five buildings since 2016, a threshold that excludes single-building noise.

As an independent measure of built and bare surface, we calculated the normalized difference built-up index (NDBI) (Zha et al., 2003) from Landsat Collection 2 surface reflectance:

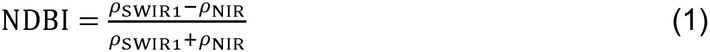

where ρ_SWIR1_ and ρ_NIR_ are the shortwave infrared (1.57 to 1.65 µm) and near infrared reflectances. We used the median of cloud-free dry-season (May to September) scenes, when crops and grass are senescent, and the index responds to roofs, roads and bare soil. Long-term composites (1990 to 2010, Landsat 5) pooled three dry seasons around each year; annual composites from 2015 used Landsat 8 and 9. The 2010 composite was wetter than the others and is shown but not interpreted.

Population came from WorldPop, with the global unconstrained 100 m estimates for 2000 to 2020 (Tatem, 2017) and the 2025 release (R2025A) for annual values from 2015 to 2025. The two releases use different covariates, so we compare change within each release and never across them.

### Roads

Road length came from the OpenStreetMap full history. Annual totals by road class and surface from 2008 to 2025 were extracted with the ohsome framework (Raifer et al., 2019), and road geometries on 1 January 2010, 2015, 2020 and 2025 were retrieved as historical snapshots. Roads were grouped as primary (motorway, trunk, primary), secondary and tertiary, residential and minor, and tracks (OSM highway=track, not a verified surface type), and by surface as paved, unpaved or not recorded. OpenStreetMap road networks are more than 80% complete in most countries (Barrington-Leigh & Millard-Ball, 2017), but the history records when a road was mapped, not when it was built, so we use the snapshots for the composition of the network and its spatial spread rather than for construction dates. Missing surface tags were retained as unknown; track classification alone does not establish an unpaved surface or road-dust exposure.

### PM_2.5_ exposure and the WHO guidelines

Annual PM_2.5_ for 2000 to 2022 came from the V5.GL.04 surface PM_2.5_ product of the Atmospheric Composition Analysis Group, which combines satellite aerosol optical depth, a chemical transport model and ground measurements at 0.01° (Van Donkelaar et al., 2021). To extend the record, we tested whether MODIS MAIAC aerosol optical depth (AOD, 1 km, to October 2026) (Lyapustin et al., 2018) could predict PM_2.5_ after 2022, with a cell anomaly model calibrated on V5.GL.04 in 2000 to 2018 and evaluated on 2019 to 2022. It added no skill: R² was 0.10, and the error (2.04 µg/m³) matched that of simply using each cell’s long-term mean (2.04 µg/m³), so we map AOD to 2026 as an aerosol indicator but report PM_2.5_ only to 2022. Daily PM_2.5_ for 2017 to 2022 came from the Global High Air Pollutants (GHAP) 1 km product (Wei et al., 2023). For each ward w and year t, we calculated the mean concentration *C_w,t_*, and for each zone z (Chitungwiza or periphery) the population-weighted mean:

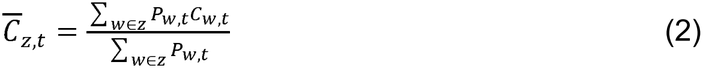

where *P_w,t_* is the ward population. Annual exposure was compared with the 2021 WHO air quality guideline of 5 µg/m³ and the interim targets of 35, 25, 15 and 10 µg/m³ (World Health Organization, 2021); daily exposure with the 24-hour guideline of 15 µg/m³, which the WHO defines as the 99th percentile, equivalent to 3 to 4 exceedance days a year. For each 1 km cell, we counted the days in each year with GHAP PM_2.5_ above 15 µg/m³.

### Screening-level attributable mortality and mapped burden

We estimated deaths attributable to PM_2.5_ above the WHO guideline with a log-linear concentration response function. The attributable fraction for ward w in year t is

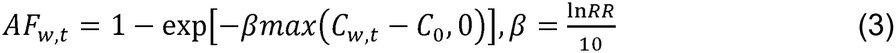

with counterfactual concentration *C*_0_ = 5 µg/m³ and relative risk RR = 1.08 (1.06 to 1.09) per 10 µg/m³ for natural-cause mortality from the systematic review by Chen and Hoek (Chen & Hoek, 2020). Attributable deaths are

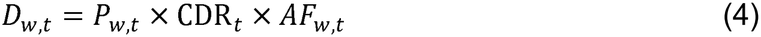

where CDRt is Zimbabwe’s national crude death rate from the World Bank (World Bank, n.d.), expressed per person (16.3 per 1,000 in 2000, 12.7 in 2010 and 8.1 in 2020). Ward populations between WorldPop epochs were interpolated log-linearly. Because local age-specific natural-cause mortality was unavailable, national all-cause mortality was used as a proxy; this does not match the natural-cause endpoint of the relative risk and makes the resulting burden a screening-level approximation rather than a validated local estimate. The reported sensitivity range varies only the relative risk and does not propagate exposure, population, or baseline mortality uncertainty. Alternative concentration–response functions may yield different estimates; the direction of overall bias cannot be established.

To map where the burden falls, we applied Eq. 3 and Eq. 4 to every 100 m cell with 2020 population and the 2018 to 2022 mean PM_2.5_, giving attributable deaths per km² per year:

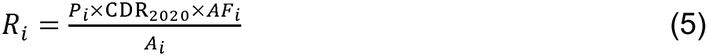

where Ai is the cell area. Cells with fewer than 10 people per km² were treated as unpopulated, and the remainder were divided into quintile mortality-density classes (very low to very high). All processing used Google Earth Engine (Gorelick et al., 2017) and Python.

### Boundary coverage and illustrative intervention scenarios

Using the reported aggregate population counts, we calculated the proportion outside the district as Pedge/(Pcore + Pedge) × 100 for the 3 km band. The analogous mortality coverage fraction was calculated using the reported counts for the rectangular map domain, not the 3 km band. For illustrative policy scenarios, we used the reported core mean concentration (15.4 µg/m³), baseline annual burden (192 deaths) and relative risk of 1.08 per 10 µg/m³. For a target T, avoided deaths were approximated as 192 × [1 − AF(T)/AF(15.4)], where AF(C) = 1 − exp[−ln(1.08) × max(C − 5, 0)/10]. Population, baseline mortality and relative risk were held constant. These aggregate scenarios are illustrative and do not estimate the effects of road paving or account for spatial heterogeneity.

## Results

### Residential development and population redistribution beyond the district

Built-up surface increased more slowly inside the district than in the surrounding band. Its built-up area rose from 8.7 km² in 1990 to 9.6 km² in 2000 and 11.7 km² in 2025, an increase of 35% in 35 years (Fig 2); the Landsat images in Fig 3 show the same pattern every two years from 1990 to 2026. The edge band grew from 1.5 km² in 1990 to 3.3 km² in 2010 and 9.5 km² in 2025, 6.3 times its 1990 extent and 82% of the town’s built-up area. Between 2015 and 2025 the edge added 4.6 km² of built-up land and the town 0.7 km². The new built-up land lies along the south-western and south-eastern boundaries and in a separate block in Seke (Fig 4a and S2 Fig).

**Fig 2.**
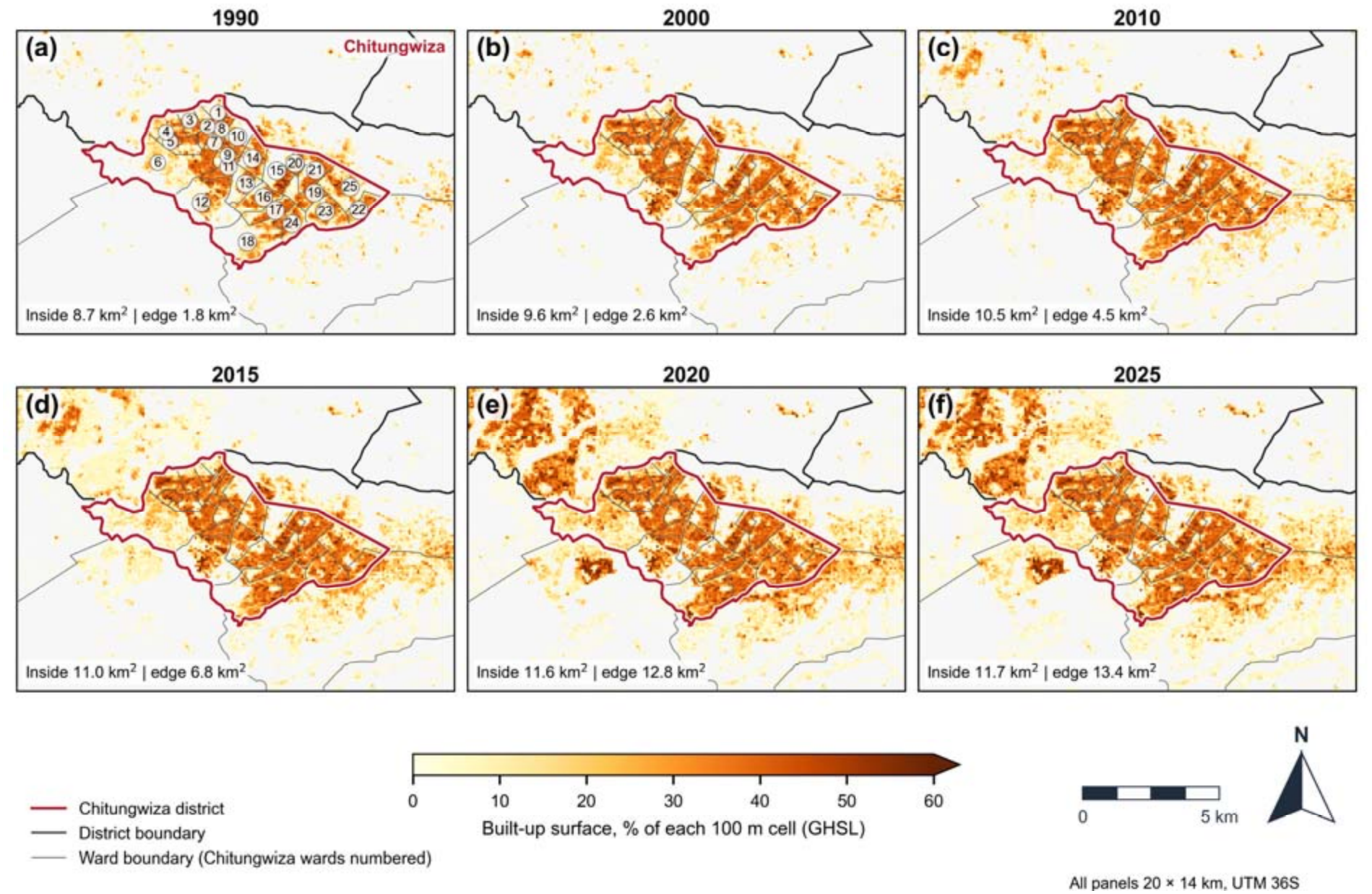
Built-up growth inside Chitungwiza and at its edge, 1990 to 2025. GHSL built-up surface as a percentage of each 100 m cell, in the product’s five-year epochs. Each panel gives the built-up area inside the district and in the rest of the map. Cells under 1% are not shown.

**Fig 3.**
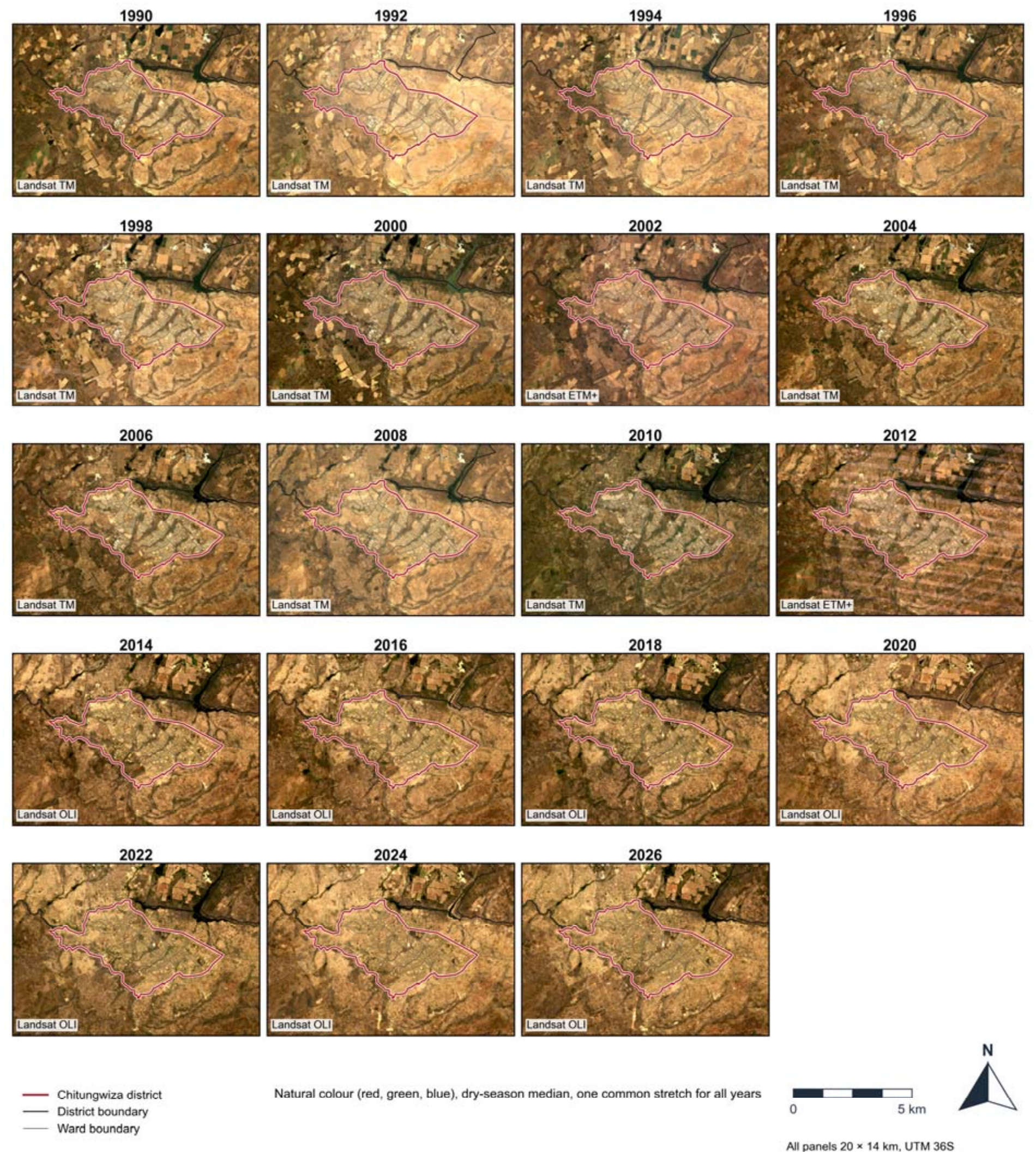
Chitungwiza from Landsat every two years, 1990 to 2026. Natural-colour median of cloud-free dry-season (May to September) scenes at 30 m, with one common colour stretch for all years. Landsat 5 TM to 2010, Landsat 7 ETM+ for 2002 (no Landsat 5 scenes) and 2012 (diagonal stripes are scan-line gaps), Landsat 8 and 9 OLI from 2014. Wards and the district boundary are overlaid; panels 20 × 14 km, UTM 36S.

**Fig 4.**
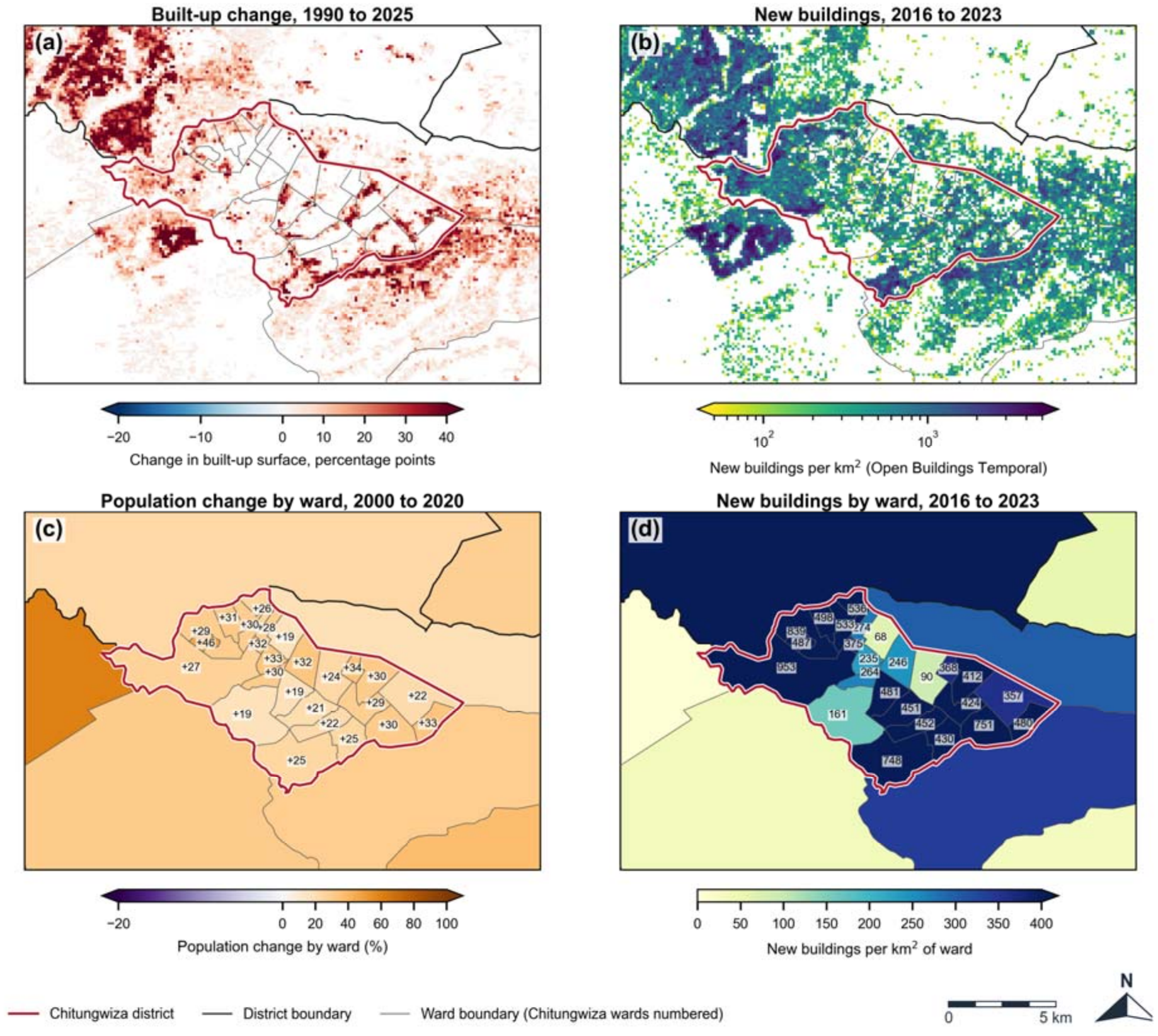
Where the city changed. (a) Change in GHSL built-up surface between 1990 and 2025, percentage points. (b) New buildings per km² between 2016 and 2023 (Open Buildings Temporal, 100 m cells, log scale). (c) Population change by ward, 2000 to 2020 (WorldPop GP), %. (d) New buildings per km² of ward area, 2016 to 2023. Numbers in (c) and (d) are values for Chitungwiza wards.

Building counts show the same shift year by year (Fig 5). Chitungwiza had 87,308 buildings in 2016 and 111,493 in 2023 (+28%); the edge had 44,594 and 94,196 (+111%), so the edge added approximately 2.1 times as many buildings as the town and accounted for approximately 67% of the combined increase. The largest single-year gain at the edge was 8,678 buildings in the year to 2022. Population rose by 17% inside Chitungwiza between 2015 and 2025 (284,319 to 333,705 in WorldPop R2025A) and by 21% at the edge (99,303 to 120,003). The edge accounted for 26.4% of the combined 2025 population (120,003 of 453,708), compared with 25.9% in 2015. Fig. 6 maps population every two years from 2000 to 2026. In the earlier WorldPop release, population inside rose from 227,214 in 2000 to 285,509 in 2020 (Fig. 7 and S2 Table).

**Fig 5.**
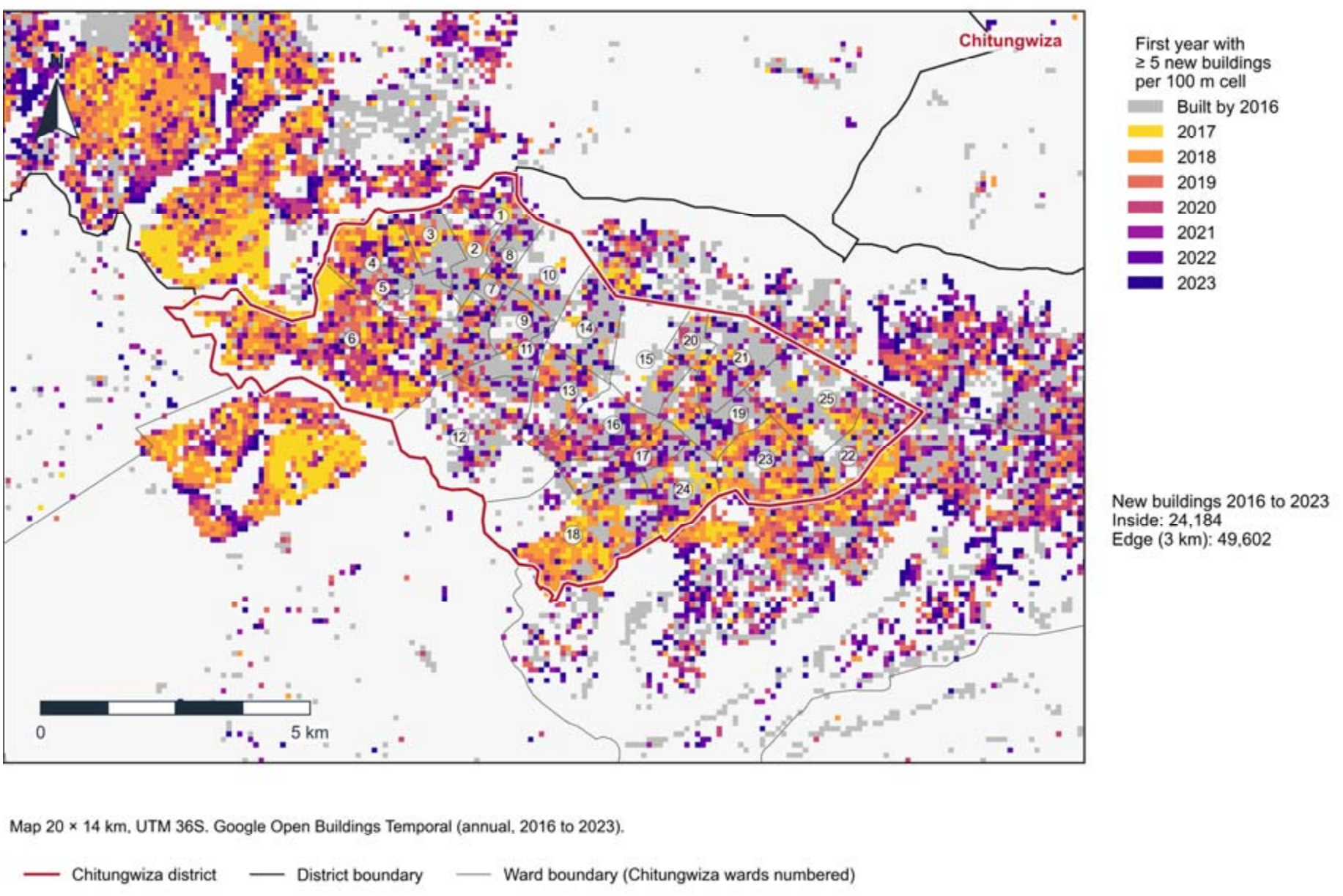
Year in which each 100 m cell first gained buildings, 2017 to 2023. Cells coloured by the first year with at least five more buildings than in 2016 (Open Buildings Temporal); grey cells were already built by 2016. Totals give new buildings inside the district and in the 3 km edge band.

**Fig 6.**
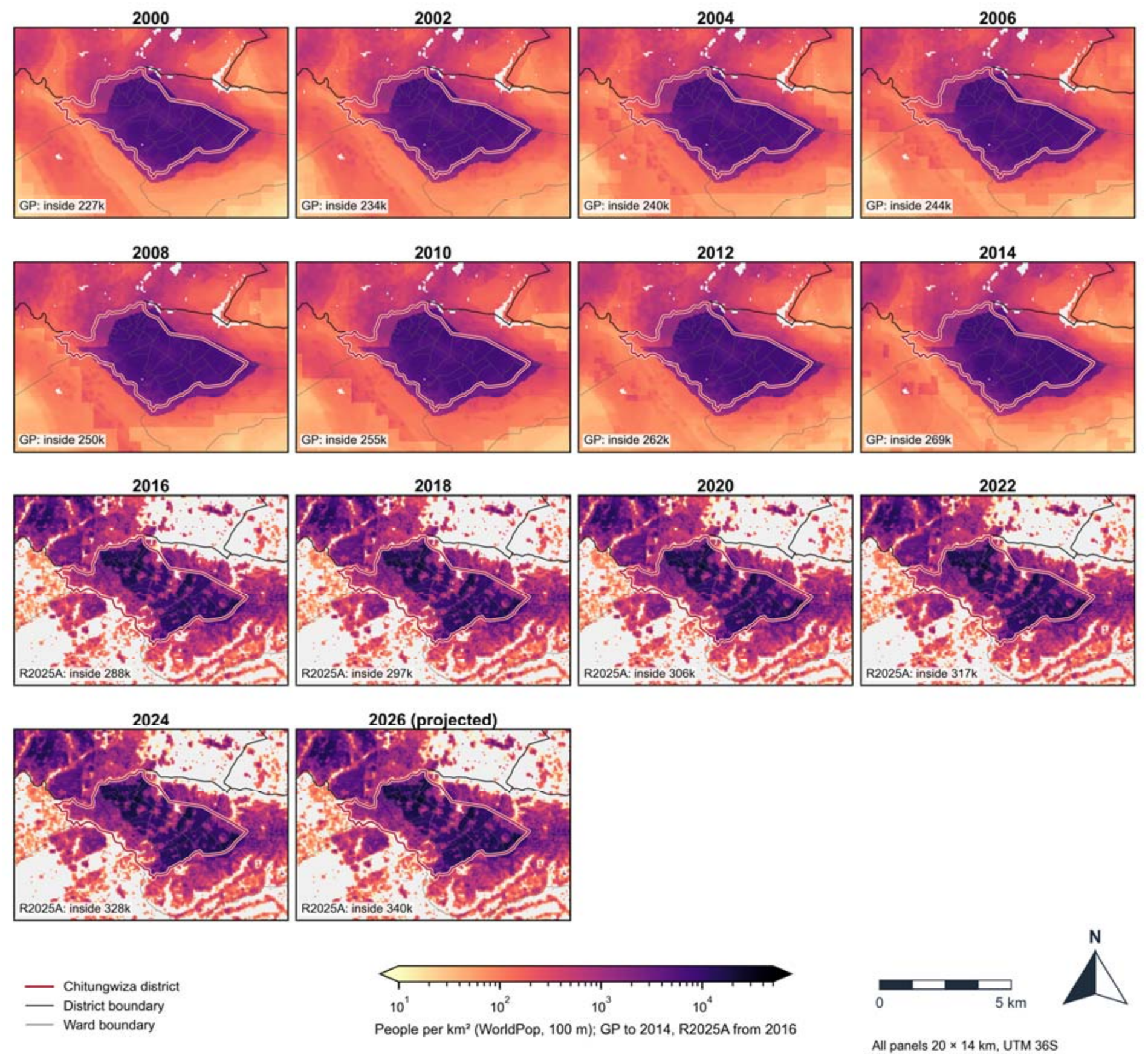
Population every two years, 2000 to 2026. People per km² on 100 m cells (log scale): WorldPop GP for 2000 to 2014 and WorldPop R2025A for 2016 to 2026 (2026 is the release’s projection). The two releases differ in level, so change is read within each release; panel text gives the population inside Chitungwiza.

**Fig 7.**
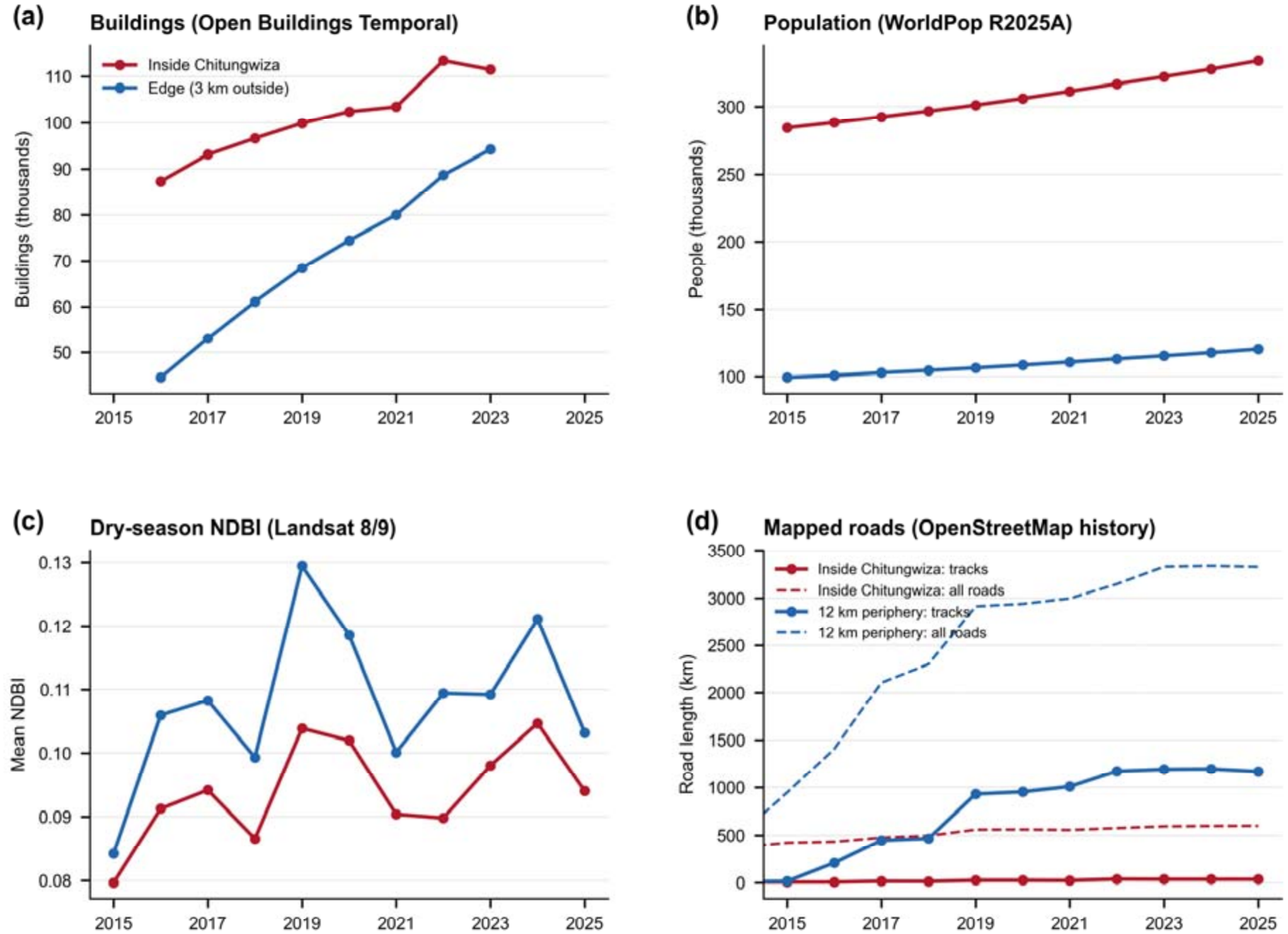
Annual change inside Chitungwiza and in the 3 km edge band, 2015 to 2025. (a) Buildings (Open Buildings Temporal). (b) Population (WorldPop R2025A). (c) Dry-season NDBI (Landsat 8 and 9, May to September median). (d) Mapped road length (OpenStreetMap history): tracks (solid) and all roads (dashed) inside Chitungwiza and in the 12 km periphery.

Dry-season NDBI was positive throughout, reflecting bare soil as well as roofs, and was higher at the edge than inside in every year from 2015 (+0.084 against +0.080; +0.103 against +0.094 in 2025). At the edge, NDBI rose by +0.019 between 2015 and 2025, consistent with changes in built and bare surfaces (S1 Fig; the full 1990 to 2026 sequence every two years is in S3 Fig).

### Mapped road infrastructure disparities between the core and edge

In 2025 the mapped network inside Chitungwiza was 600 km long, of which 37 km was tagged paved, 154 km unpaved and the rest not recorded (Fig. 1). At the edge the network was 696 km long, and 366 km (53%) were tracks, against 35 km (6%) inside.

Only 25 km at the edge (4%) were tagged paved (Fig. 8). Across the wider 12 km periphery, mapped tracks grew from 10 km in 2010 to 1,169 km in 2025, while all mapped roads grew from 186 to 3,325 km. Part of this growth reflects new mapping, but the mapped tracks spatially coincide with areas of building growth (Fig. 5 and Fig. 8).

**Fig 8.**
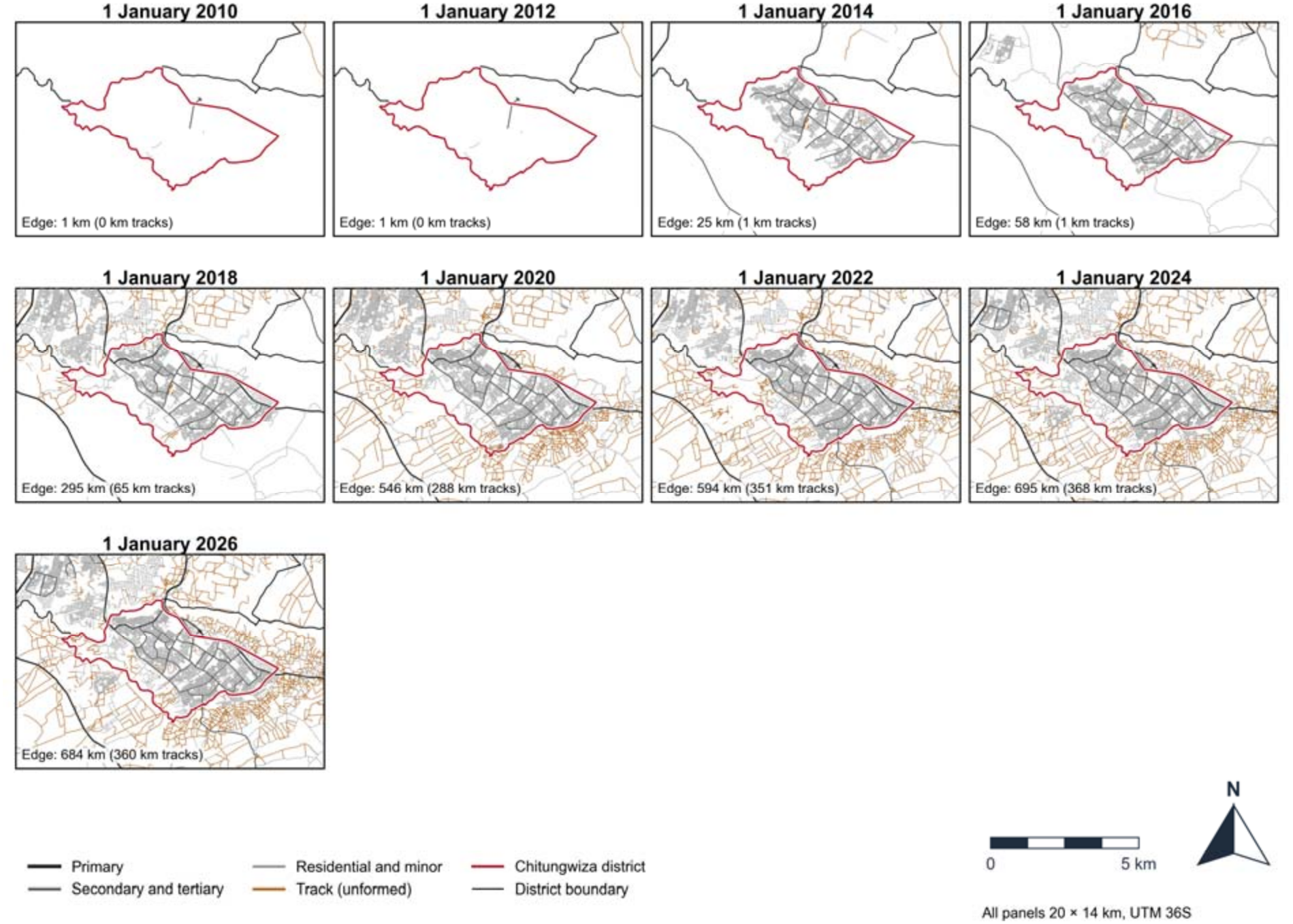
Mapped road network every two years, 1 January 2010 to 2026. OpenStreetMap history snapshots by road class; tracks denote the OSM highway classification. Panel text gives the mapped length and track length in the 3 km edge band. Growth in mapped length combines new roads and new mapping.

This does not establish road construction dates or surface upgrading. Mapped every two years, the network in the edge band grew from 1 km in 2010 to 684 km on 1 January 2026, and its tracks from 0 to 360 km (Fig 8).

### Estimated ambient PM_2.5_ consistently exceeded WHO guidelines

Population-weighted annual _PM2.5_ in Chitungwiza ranged from 12.2 µg/m³ (2000) to 19.8 µg/m³ (2001) between 2000 and 2022 (Fig 9 and Fig 10), 2.4 to 4.0 times the WHO guideline, and was above interim target 3 (15 µg/m³) in 15 of 23 years. All assessed ward annual means exceeded the guideline in every assessed year. Exposure was spatially uniform at the 1 km scale of the product: ward means in 2018 to 2022 ranged only from 14.8 to 16.3 µg/m³, and the 2018 to 2022 mean was 15.4 µg/m³ inside Chitungwiza and 16.5 µg/m³ in the periphery. The annual PM_2.5_ product version analysed here ends in 2022. MODIS aerosol optical depth, available to October 2026, averaged 0.136 over Chitungwiza in January to October 2026, against 0.137 to 0.182 in 2000 to 2022 (S4 Fig), but it could not be converted to PM_2.5_ reliably (see Methods), so we do not report PM_2.5_ after 2022.

**Fig 9.**
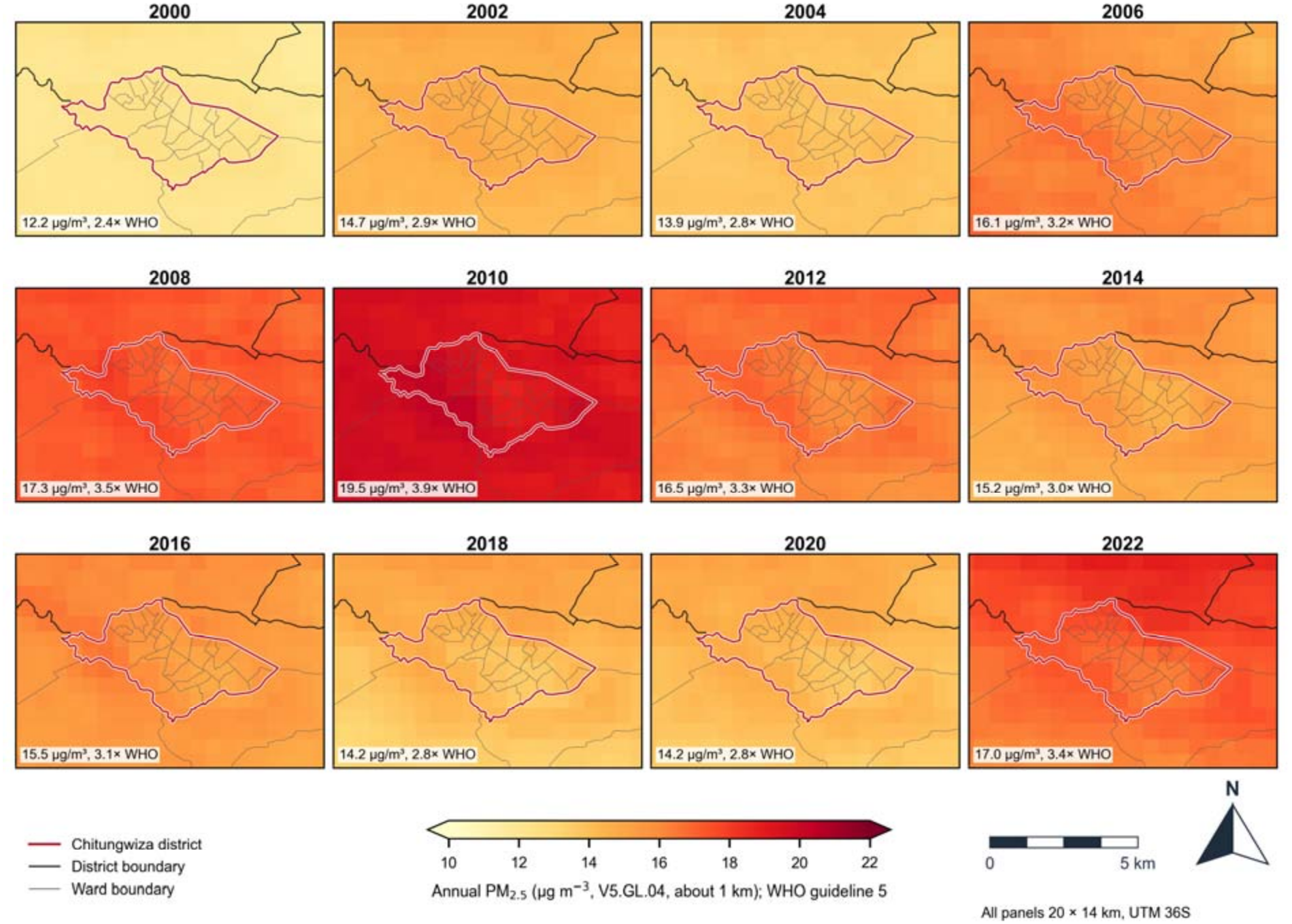
Annual PM_2.5_ every two years, 2000 to 2022. V5.GL.04 annual mean PM_2.5_ at about 1 km (µg/m³) on a shared colour scale. Panel text gives the mean inside Chitungwiza and its ratio to the WHO 2021 guideline of 5 µg/m³. The analysed version ends in 2022; aerosol optical depth to 2026 is in S4 Fig.

**Fig 10.**
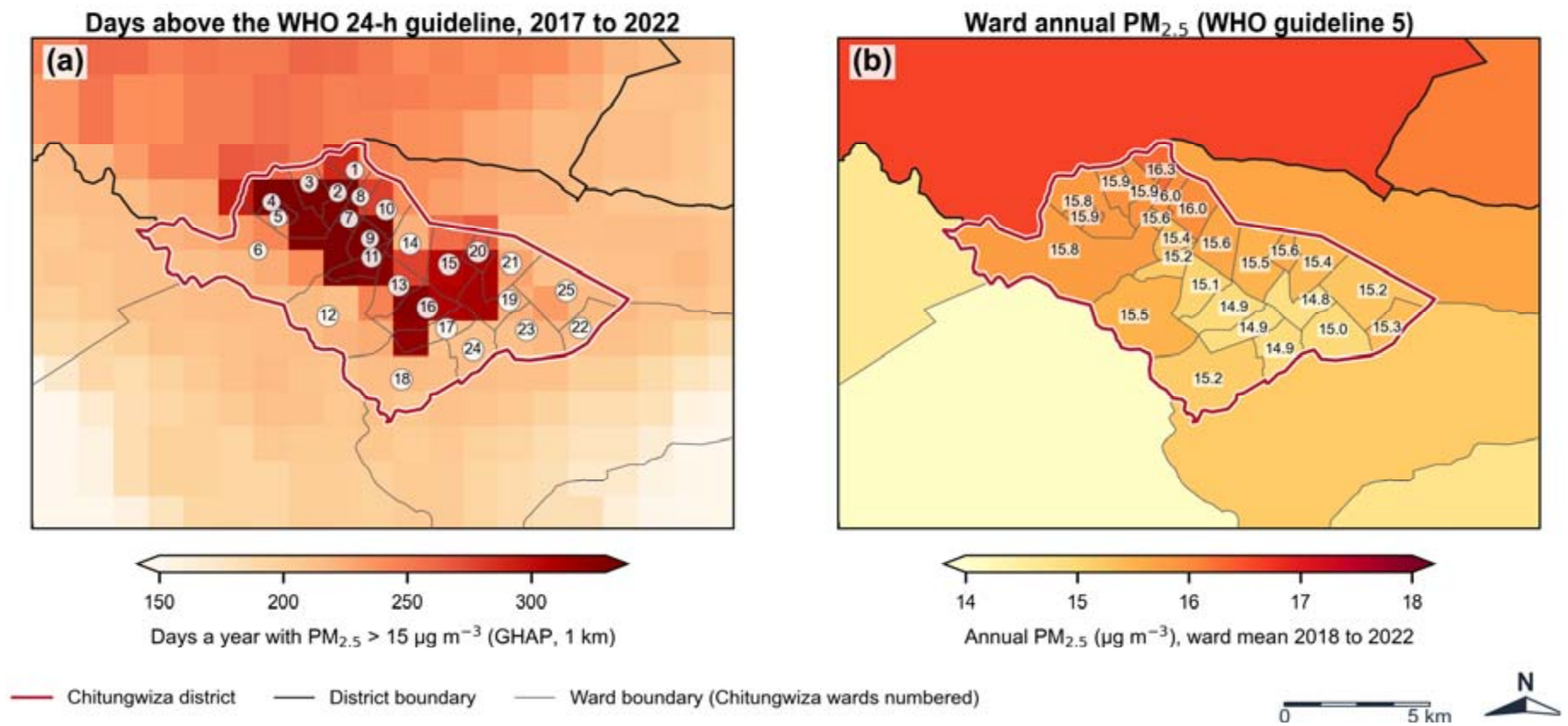
Exposure against the WHO guidelines. (a) Mean days a year with GHAP daily PM_2.5_ above the WHO 24-hour guideline of 15 µg/m³, 2017 to 2022 (1 km). (b) Ward mean annual PM_2.5_, 2018 to 2022 (V5.GL.04), with values printed for Chitungwiza wards.

Daily exposure exceeded the WHO 24-hour guideline on most days. Estimated ambient concentrations in Chitungwiza exceeded the threshold on average on 262 days a year above 15 µg/m³ in 2017 to 2022, against 232 in the periphery, with a high of 310 days in 2018 and a low of 171 in 2022 (Fig. 10). The WHO 99th-percentile benchmark corresponds to approximately 3–4 exceedance days annually. Exceedance followed the dry season: from August to October, Chitungwiza averaged 29 days a month above 15 µg/m³, nearly every day, with a mean PM_2.5_ of 27.1 µg/m³, against 13 days and 14.7 µg/m³ in December and January. Unlike the annual product, the daily product resolved a hotspot in the dense northern and central wards: wards 2, 3, 7, 9 and 16 had the most exceedance days, up to 347 a year, against 217 in the least affected ward (S2 Fig).

### Estimated mortality burden and geographical coverage

The screening-level model estimated 192 PM2.5-attributable deaths annually inside Chitungwiza in 2018–2022 (relative-risk sensitivity range 147–214), and 6,223 over 2000–2022 (Figs 11 and 12). This corresponds to 7.7% of expected deaths under the national crude mortality proxy and 63 per 100,000 annually (ward range 60–68).

**Fig 11.**
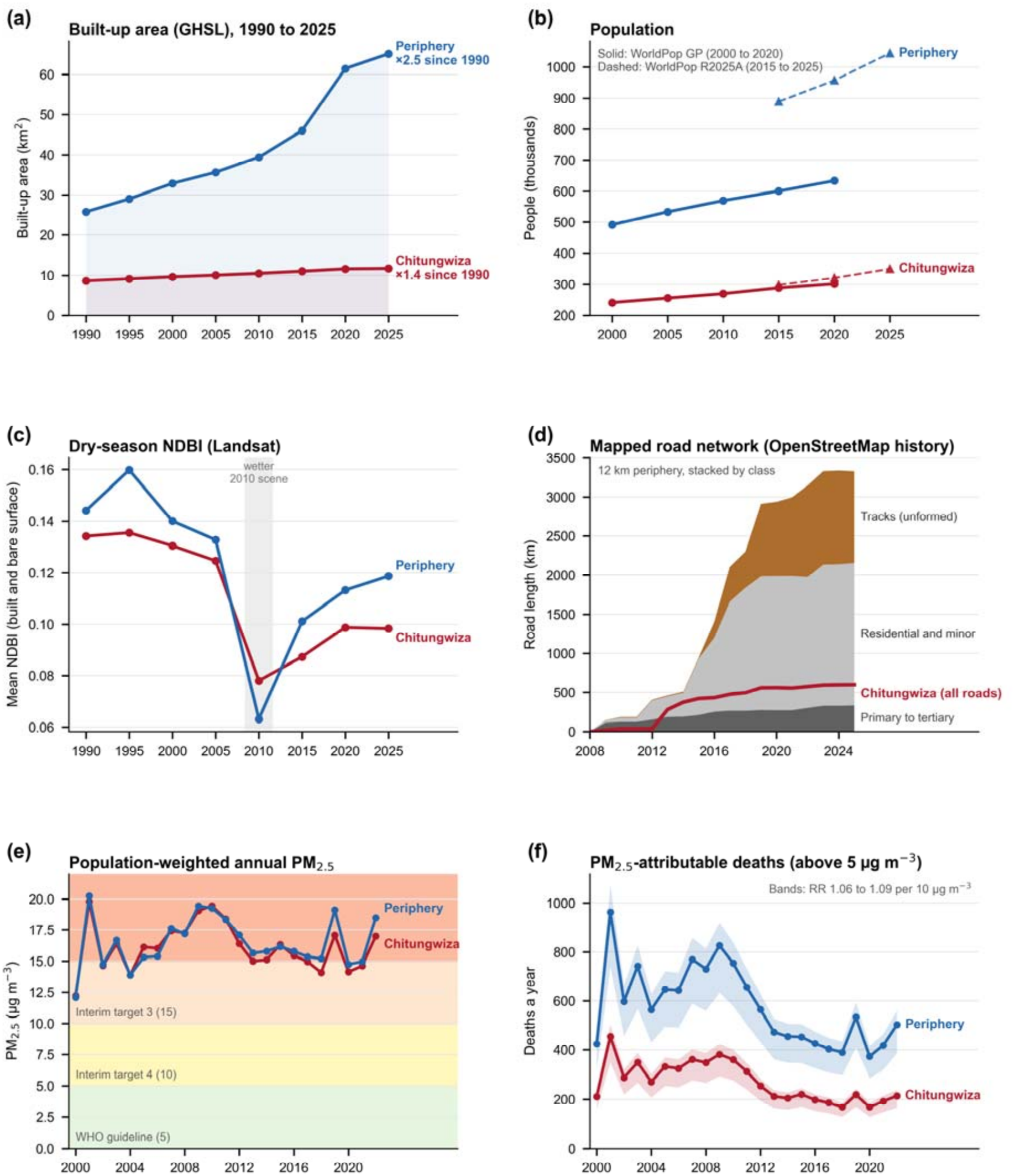
Thirty-five years of change in Chitungwiza and its periphery. (a) GHSL built-up area, with growth since 1990. (b) Population (WorldPop GP, solid, and R2025A, dashed; the releases are not joined). (c) Dry-season NDBI; the shaded 2010 composite was wetter than the others. (d) Mapped road length by class in the 12 km periphery (stacked) and all roads inside Chitungwiza (line). (e) Population-weighted annual PM_2.5_ over the WHO guideline and interim-target bands. (f) PM_2.5_-attributable deaths above 5 µg/m³; bands show RR 1.06 to 1.09 per 10 µg/m³. Chitungwiza = its 25 wards; periphery = the 28 wards within 12 km.

**Fig 12.**
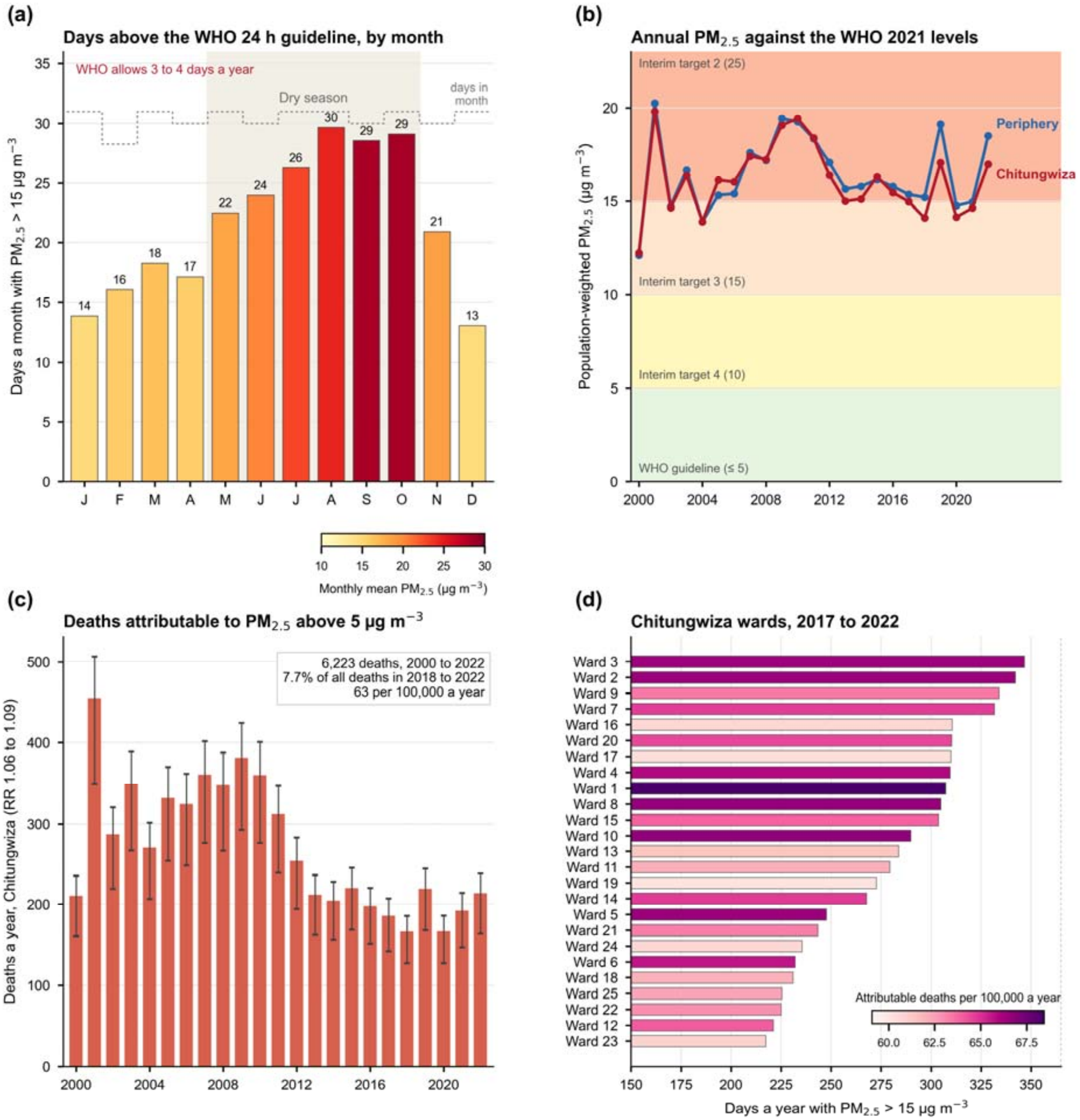
The health impact of PM_2.5_ in Chitungwiza. (a) Days a month with GHAP daily PM_2.5_ above the WHO 24-hour guideline (15 µg/m³), 2017 to 2022 mean, bars coloured by monthly mean PM_2.5_; the dotted line marks the days in each month and the shaded months are the dry season. (b) Population-weighted annual PM_2.5_ (V5.GL.04) for Chitungwiza and its 12 km periphery over the WHO guideline and interim-target bands. (c) Deaths attributable to PM_2.5_ above 5 µg/m³ in Chitungwiza each year, with whiskers for RR 1.06 to 1.09 per 10 µg/m³; the box gives the total, the share of all deaths and the rate per 100,000 for 2018 to 2022. (d) The 25 Chitungwiza wards ranked by days above 15 µg/m³ (2017 to 2022), coloured by attributable deaths per 100,000 a year (2018 to 2022).

Estimated annual deaths peaked at 455 in 2001. In the separate map-domain assessment using 2020 population and mean 2018–2022 concentrations, 178 estimated deaths annually occurred inside the district and 61 outside it, equivalent to 25.5% (61/239) of the mapped total outside the district. This percentage applies only to the rectangular map extent, not the 3 km band. Mortality density largely followed population density (Fig. 13); 95% of populated cells inside and 28% outside were in the upper two mortality-density quintiles. These are counts per unit area, not individual risks. Table 2 distinguishes the domains.

**Fig 13.**
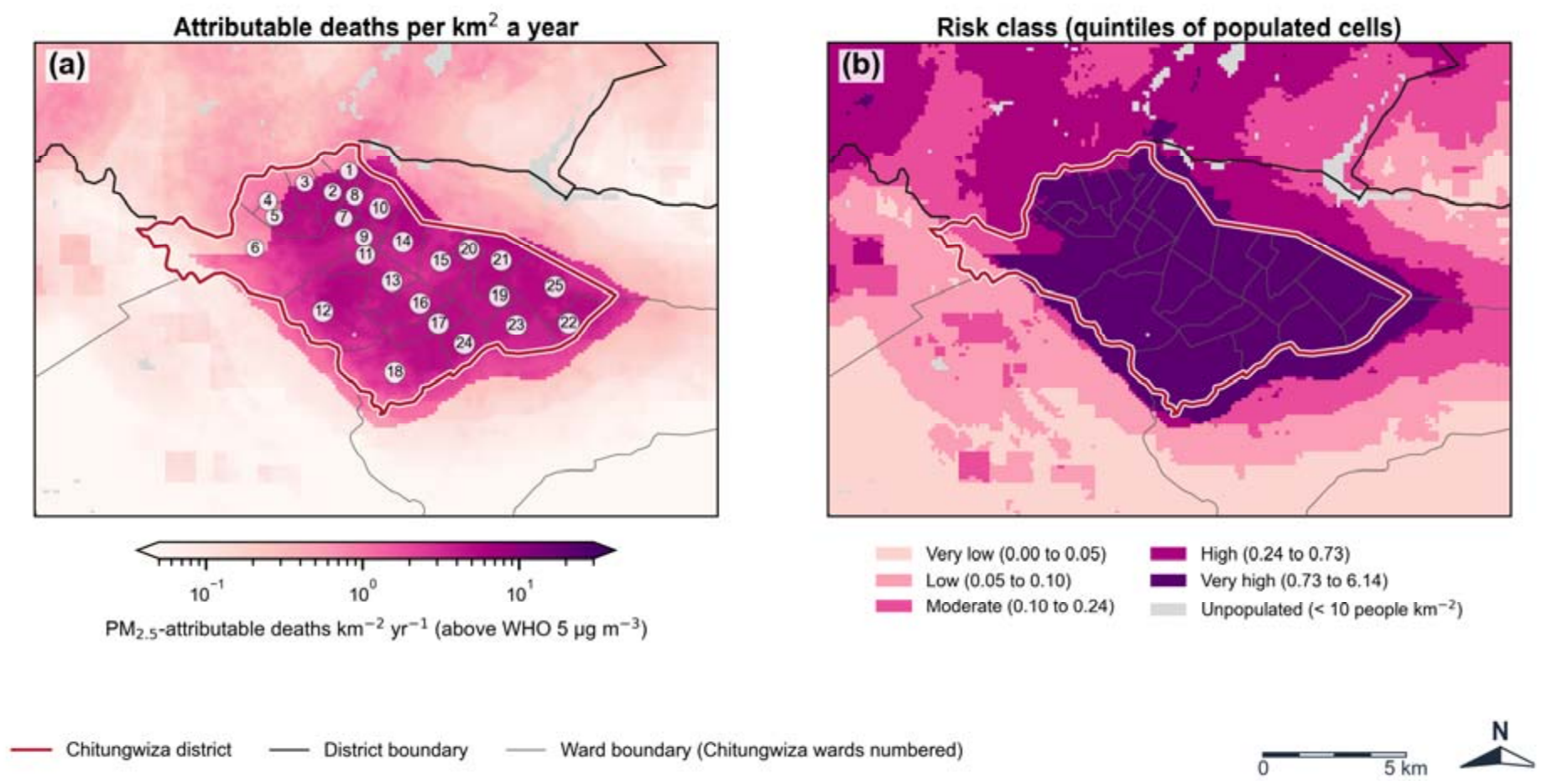
**Mapped estimated mortality density from PM_2.5_ above the WHO guideline, 2020**. (a) Attributable deaths per km² per year (Eq 5; 2020 population, 2018 to 2022 mean PM2.5, RR 1.08 per 10 µg/m³), log scale. (b) Quintile mortality-density classes of populated cells (≥ 10 people per km²), with class limits in deaths per km² per year.

**Table 2.** Development, infrastructure and estimated health burden by geographical domain.

| **Indicator** | **Inside Chitungwiza** | Outside district (domain specified) |
|---|---|---|
| Built-up area 1990 (km<sup>2</sup>) | 8.7 | 1.5 |
| Built-up area 2025 (km<sup>2</sup>) | 11.7 | 9.5 |
| Buildings 2016 | 87,308 | 44,594 |
| Buildings 2023 | 111,493 | 94,196 |
| Population 2015 (R2025A) | 284,319 | 99,303 |
| Population 2025 (R2025A) | 333,705 | 120,003 |
| Dry-season NDBI 2015 | +0.080 | +0.084 |
| **Indicator** | **Inside Chitungwiza** | Outside district (domain specified) |
| Dry-season NDBI 2025 | +0.094 | +0.103 |
| Mapped roads 2025 (km) | 600 | 696 |
| of which tracks (km) | 35 | 366 |
| of which tagged paved (km) | 37 | 25 |
| Estimated deaths/year (2020 map domain) | 178 | 61 |
| Populated cells in upper two mortality-density quintiles (%) (map domain) | 95 | 28 |

Development and infrastructure rows compare the district with the 3 km band. Mortality rows compare the district with the remainder of the 20 × 14 km map extent. These external areas are not interchangeable. Population figures use WorldPop R2025A only.

### Illustrative health benefits of lower ambient concentrations

Under the aggregate scenario assumptions, reducing annual mean PM_2.5_ from 15.4 µg/m³ to 15, 10 and 5 µg/m³ would correspond to approximately 7, 98 and 192 fewer modelled attributable deaths annually, respectively. These are conditional illustrations of potential benefits relative to the selected counterfactual, not forecasts or estimates of an individual intervention.

## Discussion

### Principal findings

The principal finding is a geographical mismatch between the administrative district and the distribution of growing residential development and modelled air pollution-related health burden. The 3 km band contained over one-quarter of the combined population in 2025 and approximately two-thirds of the additional buildings in 2016–2023. In the separate mapped mortality domain, approximately one-quarter of the estimated burden occurred outside the district. Annual ambient PM_2.5_ remained above the WHO guideline across assessed wards, while daily exceedance was particularly frequent in the late dry season. Estimated mortality density concentrated in the populated core. These findings support assessing environmental health across administrative boundaries, while recognising that the chosen spatial domain influences the resulting burden estimates.

### Health implications

The screening model suggests a substantial potential health burden, but the absolute mortality estimate is uncertain because local mortality and age structure were not incorporated. Frequent daily exceedances indicate acute health concerns in addition to the chronic exposure context (Liu et al., 2019; Orellano et al., 2020); acute and chronic mortality estimates should not be summed because they may overlap. Morbidity, including respiratory illness and adverse pregnancy outcomes, was not quantified (Bachwenkizi et al., 2022; Mehta et al., 2013). Coarse particulate exposure was also outside the scope of the analysed PM_2.5_ products.

Population growth could increase the absolute burden even without rising concentrations. Holding the estimated core rate of 63 per 100,000 constant, 10,000 additional residents would correspond to approximately 6.3 additional modelled deaths annually; this is a conditional illustration, not a prediction for the peri-urban population. Wards 2, 3, 7, 9 and 16, with frequent daily exceedances, warrant consideration for surveillance, while expanding settlements require monitoring to establish whether additional local exposure exists.

The observed differences in mapped infrastructure suggest a potential environmental equity concern: growing populations outside the district may experience different infrastructure conditions while remaining exposed to elevated regional pollution. However, socioeconomic status, healthcare access, individual vulnerability, and road-specific concentrations were not measured. The study therefore identifies spatial disparities and surveillance priorities rather than demonstrating individual-level health inequity.

### Comparison with other African cities

Our concentrations are consistent with global estimates for African cities, where population-weighted PM_2.5_ exceeds the WHO guideline almost everywhere, and urban burdens have risen since 2000 (Southerland et al., 2022), and with low-cost sensor networks in Accra and Nairobi, which measured PM_2.5_ well above the guideline (deSouza et al., 2017; Raheja et al., 2023). Chitungwiza is therefore not an outlier; it is typical of a medium-sized African city in which no monitoring exists. What our study adds is the time dimension and the urban edge. Studies of informal settlements describe their health risks in terms of crowding, sanitation and insecure tenure (Ezeh et al., 2017; Lilford et al., 2017), and studies of Zimbabwe’s peri-urban land markets describe how land barons and weak enforcement produce them (Bhanye et al., 2024; Chirisa & Muhomba, 2013; Rwodzi & Muzorewa, 2023). We show how fast that edge has grown in Chitungwiza and the contrasting mapped road composition, providing context for future investigation of infrastructure-related exposure.

### Road infrastructure as a potential local exposure pathway

Road dust is a plausible local exposure pathway, especially during dry periods (Etyemezian, 2003; Gaita et al., 2014; Samiksha et al., 2017). Regional source assessments also identify windblown dust and residential combustion as important contributors (McDuffie et al., 2021). The observed dry-season PM_2.5_ peak is consistent with several mechanisms, including dust, biomass burning, and meteorological conditions; the present analysis cannot distinguish their contributions. The approximately 1 km PM_2.5_ products do not resolve individual road gradients or quantify PM_10_. Consequently, additional near-road exposure remains a hypothesis requiring paired PM_2.5_ and PM_10_ monitoring, verified surface classifications and traffic information. The estimated mortality burden cannot be attributed to unpaved roads.

### Implications

Environmental health surveillance should consider the district and surrounding settlements jointly, with explicitly defined reporting boundaries and coordination between neighbouring authorities. The mapped infrastructure contrasts can inform field verification and prioritisation of monitoring along paved and unpaved roads. Calibrated low-cost PM_2.5_ and PM_10_ sensors, as demonstrated in Accra and Nairobi (deSouza et al., 2017; Raheja et al., 2023), could be paired with traffic, meteorology and respiratory surveillance, particularly during August–October. Dust suppression and road upgrading merit evaluation, but their health benefits cannot be quantified without intervention-specific exposure evidence. The illustrative WHO target scenarios demonstrate the potential value of reducing overall ambient pollution, irrespective of source.

### Limitations

Several limitations affect interpretation. Satellite-derived concentrations are model estimates with sparse regional ground validation and cannot represent personal exposure, individual roads, or PM_10_. OpenStreetMap history conflates mapping effort and infrastructure change; missing surface information and unverified track classifications restrict inference. Satellite imagery cannot establish legal settlement status, and GHSL 2025 values should be interpreted according to the product’s estimation or projection status. The 3 km band, wider ward panel and rectangular mortality map represent distinct domains; boundary sensitivity has not been tested. WorldPop releases use differing methods and are not joined into a single trend. The screening mortality model transfers an international natural-cause relative risk to national all-cause crude mortality, without local age structure or cause-specific rates. Its uncertainty range reflects only relative-risk variation, and the direction of bias is unknown. The annual PM_2.5_ analysis ends in 2022, before the most recent development observations. No causal relationship between urban growth, road infrastructure and mortality is established. Future analyses should harmonise domains and years, validate road surfaces, estimate population proximity to roads, update PM_2.5_ products, use endpoint-matched local mortality where feasible, propagate uncertainty and decompose demographic, exposure and mortality-rate contributions to burden change.

## Conclusions

Residential development beyond Chitungwiza’s administrative boundary accounted for a substantial share of recent growth and population. Estimated ambient PM_2.5_ consistently exceeded WHO guidelines, and a screening-level mortality assessment identified a substantial potential burden both inside and outside the district. The results demonstrate the importance of explicitly defining the geographical coverage of urban environmental health assessments. Infrastructure disparities identify potential monitoring priorities but do not establish road-specific exposure or mortality. Cross-boundary surveillance, local mortality data, and validated particulate monitoring are needed to inform equitable air quality management and evaluate infrastructure interventions.

## Data availability

All input data are openly available: GHSL GHS-BUILT-S R2023A (https://human-settlement.emergency-.copernicus.eu), Google Open Buildings Temporal v1 and Landsat Collection 2 (Google Earth Engine catalogue), WorldPop(https://www.worldpop.orgV5.GL.04 PM_2.5_ (https://sites.wustl.edu/-acag/datasets/-surface-pm2-5/), GHAP PM_2.5_ (https://doi.org/10.5281/zenodo.10800980), OpenStreetMap history through the ohsome API and Overpass (https://www.openstreetmap.org, ODbL), geoBoundaries (https://www.geoboundaries.org) and World Bank crude death rates (https://data.worldbank.org/-indicator/SP.DYN.CDRT.IN). The code and derived ward-level datasets are archived on Zenodo (https://doi.org/10.5281/zenodo.23764046) and on GitHub (https://github.com/Hbnyoni/chitungwiza-edge-exposure) (Nyoni et al., 2026)

## Ethics statement

The study used only publicly available, aggregated data and involved no human participants, so ethical approval was not required.

## Author contributions

**Handsome Bongani Nyoni** and **Daniel Tigere** contributed to the conceptualization, methodology, investigation, formal analysis, validation, visualization, and preparation of the original manuscript draft. **Perez Livias Moyo** contributed to conceptualization, validation, manuscript review, and editing**. Lesly Chawira** contributed to writing the original draft, manuscript review, and editing. **Arthur Shirichena** contributed to writing the original draft, manuscript review and editing, particularly concerning the legal, regulatory and environmental governance dimensions of the study.

## Data Availability

All input data are openly available: GHSL GHS-BUILT-S R2023A (https://human-settlement.emergency.copernicus.eu), Google Open Buildings Temporal v1 and Landsat Collection 2 (Google Earth Engine catalogue), WorldPop (https://www.worldpop.org), V5.GL.04 PM[ER7.1]2.5 (https://sites.wustl.edu/acag/datasets/surface-pm2-5/), GHAP PM2.5 (https://doi.org/10.5281/zenodo.10800980), OpenStreetMap history through the ohsome API and Overpass (https://www.openstreetmap.org, ODbL), geoBoundaries (https://www.geoboundaries.org) and World Bank crude death rates (https://data.worldbank.org/indicator/SP.DYN.CDRT.IN). The code and derived ward-level datasets are archived on Zenodo (https://doi.org/10.5281/zenodo.23764046) and on GitHub (https://github.com/Hbnyoni/chitungwiza-edge-exposure) (Nyoni et al., 2026).

https://www.worldpop.org

https://sites.wustl.edu/acag/datasets/surface-pm2-5/

https://doi.org/10.5281/zenodo.10800980

https://www.openstreetmap.org

https://www.geoboundaries.org

https://data.worldbank.org/indicator/SP.DYN.CDRT.IN

https://doi.org/10.5281/zenodo.23764046

https://github.com/Hbnyoni/chitungwiza-edge-exposure

